# Motivation, stigma and post-acute psychological outcomes after psychedelic use: insights from the Italian Global Psychedelic Survey 2025

**DOI:** 10.64898/2026.12.16.26370569

**Authors:** Lo Jacono Alessandro, Dal Bianco Beatrice, Jelmoni Alice, Cicchi Lucia, Fesce Fabio, Anastasi Andrea, Kruger Daniel, Aday Jacob S., Lake Stephanie, Lucas Philippe, Buonarroti Matteo

## Abstract

**Rationale:** Psychedelic substances show therapeutic promise, but evidence largely comes from controlled trials. Real-world post-acute difficulties, particularly anxiety and depression, remain underexamined in relation to motivations for use and socio-cultural factors such as stigma.

**Objectives:** To examine whether motivations for psychedelic use, motivational breadth, self-rated experience, and perceived stigma are associated with post-acute anxiety and depressive outcomes, assessed both as binary symptom presence and as continuous burden using a composite Total Burden index.

**Methods:** Data came from the Italian subsample of the Global Psychedelic Survey 2025 (N = 532). Post-acute anxiety and depression were assessed as binary outcomes and through a Total Burden index integrating symptom presence, duration, severity, and functional interference. Motivations were modeled compositionally, with recreational use as reference. Regression models adjusted for age, sex, self-rated psychedelic experience, and perceived stigma.

**Results:** Post-acute anxiety was reported by 18.5% of respondents and depression by 37.4%. Enhancement-oriented motivations were associated with lower likelihood and burden of depressive outcomes and lower anxiety burden. Greater motivational breadth was associated with higher likelihood of anxiety and depression presence and increased burden across outcomes. Perceived stigma was positively associated with anxiety and depression presence and with depression burden. Younger age and female sex were associated with depression outcomes but not anxiety. Findings were robust across alternative model specifications.

**Conclusions:** Motivational structure and perceived stigma were associated with post-acute psychological outcomes in this naturalistic Italian sample, supporting intention- and stigma-sensitive approaches to psychedelic risk assessment, harm reduction, and public health policy.

## 1. Introduction

Psychedelic substances have long been used across diverse motivational and socio-cultural contexts, including ritual, ceremonial, religious, therapeutic, recreational, and self-exploratory practices (Bathie et al., 2022). In the twentieth century, they were reintroduced into scientific and psychotherapeutic research while also becoming embedded in underground and countercultural settings (Nichols et al., 2021). Today, the psychedelic renaissance has further diversified the reasons for use, spanning clinical interest, self-medication, personal growth, spirituality, creativity, and recreation (Soylemez et al., 2025). This motivational heterogeneity is increasingly relevant from a public health and policy perspective, particularly as evidence of therapeutic potential continues to grow in controlled clinical settings (Reiff et al., 2020; Davis et al., 2021; Raison et al., 2023; Muttoni et al., 2019). However, because this evidence largely derives from tightly controlled trials conducted under standardized conditions, it offers limited insight into how psychedelics are used and experienced in real-world settings, where motivations, contexts, and populations are more heterogeneous (Carhart-Harris et al., 2018; Golden et al., 2022). This variability may shape both beneficial and adverse outcomes, underscoring the need for large-scale observational data to inform harm reduction and policy-relevant risk assessment (Hinkle et al., 2024; Goldberg et al., 2020; Evans et al., 2023).

The Global Psychedelic Survey (GPS) 2025 is a large-scale international cross-sectional self-report study designed to characterize patterns of psychedelic use, motivations, and associated outcomes across diverse populations (Lake & Lucas, 2024; Kopra et al., 2023). By capturing real-world experiences, these datasets complement clinical research and support a more ecologically valid understanding of substance use behaviors and their consequences (Raison et al., 2022; Nayak et al., 2023). However, despite its global scope, context-specific analyses remain necessary, as regulatory environments and socio-cultural contexts may systematically shape both exposure patterns and post-acute outcomes (Siegel et al., 2024; Jones et al., 2025).

While acute challenging experiences are often transient, increasing attention has been directed toward post-acute psychological difficulties that may persist beyond the period of intoxication and represent a potential source of longer-term burden (Evans et al., 2023; Olofsson et al., 2026). These outcomes include anxiety, depressive symptoms, affective dysregulation, and impairments in psychosocial functioning (Goldberg et al., 2020). Although less frequently reported than therapeutic benefits, such outcomes represent a relevant public health concern, particularly in unregulated settings (Hinkle et al., 2024; Bremler et al., 2023).

At the individual level, psychedelic outcomes are increasingly conceptualized as emergent properties of interactions between pharmacological effects and extra-pharmacological factors, often referred to as “set and setting” (Carhart-Harris et al., 2018; Hartogsohn, 2024; Golden et al., 2022). Within this broader framework, motivations for use represent an important yet underexplored determinant of real-world outcomes. Motivations for psychedelic use can be conceptualized across distinct domains, including enhancement-oriented motivations (e.g., well-being, self-exploration, spirituality), problem-focused or compensatory motivations (e.g., self-treatment of psychological or behavioral conditions), and recreational use (Basedow & Kuitunen-Paul, 2022) These motivational profiles may reflect underlying needs, expectations, and patterns of engagement with substances, consistent with expectancy-based models of psychedelic effects (Studerus et al., 2012; Aday et al., 2022; Zeifman et al., 2025), potentially influencing both immediate experiences and post-acute outcomes.

Beyond specific motivational orientations, the breadth of motivations may capture the degree of heterogeneity or diffuseness in substance use intentions, which may be associated with less structured use contexts and increased vulnerability to adverse outcomes (Votaw et al., 2021). Understanding these patterns may therefore contribute to identifying risk profiles relevant for harm reduction strategies.

The Italian context represents a particularly informative case for examining these dynamics. Psychedelic substances remain prohibited within a restrictive regulatory framework (Gründer et al., 2026; Marazziti et al., 2026) and are embedded within a socio-cultural environment characterized by substantial stigma (Žuljević et al., 2024a; Žuljević et al., 2024b). This configuration may shape not only patterns of access and use but also downstream processes related to meaning-making and engagement with care (Belouin et al., 2018). In this context, stigma may act as a structural determinant of health (Quinn & Chaudoir, 2009), amplifying psychological burden through concealment (Quinn et al., 2017; Hunter et al., 2017) and reduced interaction with healthcare services (Luderer et al., 2026).

A further limitation in the literature concerns the operationalization of adverse outcomes. Existing studies frequently rely on binary indicators or single symptom dimensions, which inadequately capture the multidimensional nature of psychological burden (Cohen et al., 2013). To address this limitation, the present study operationalizes post-acute anxiety and depressive outcomes using a composite Total Burden index, defined as a continuous measure integrating symptom occurrence, duration, severity, and functional interference.

Data for this study were drawn from the Global Psychedelic Survey (GPS2025), a large-scale, cross-national online survey sponsored by the Michigan Psychedelic Center (University of Michigan) and conducted in 2025. The survey, available in 18 languages, assessed naturalistic psychedelic use among adults worldwide and represents the most comprehensive effort of its kind to date. Using data from the Italian subsample (Buonarroti et al., 2026), this study examines whether motivational composition and motivational breadth (Basedow & Kuitunen-Paul, 2022), self-rated psychedelic experience (Romeo et al., 2025; Romeo et al., 2026), and perceived stigma are associated with both the presence and burden of post-acute anxiety and depressive symptoms (Goldberg et al., 2020; Nayak et al., 2023). Motivational variables are modeled compositionally to account for their interdependence, with recreational use as the reference category, enabling interpretation of motivational profiles relative to a purely recreational baseline (Basedow & Kuitunen-Paul, 2022). Additional analyses assess the construct validity of motivational domains and explore the relationship between perceived stigma and disclosure of psychedelic use to healthcare providers (Boehnke et al., 2023; Glynos et al., 2023).

By integrating multidimensional outcome measurement (Aday et al., 2020) with compositional modeling of motivations (Basedow & Kuitunen-Paul, 2022) and situating the analysis within a specific socio-cultural and regulatory context (Hinkle et al., 2024), this study aims to advance a more mechanistically informative and context-sensitive framework for understanding variability in post-acute outcomes following naturalistic psychedelic use. These findings may inform risk stratification and contribute to the translation of psychedelic research into real-world settings, with potential implications for harm reduction, and public health policy (Hutchison et al., 2025; Yonezawa et al., 2026).

## 2. Methods

### 2.1 Participants and Eligibility

To be eligible for inclusion in the present analysis, participants were required to meet the following criteria: (i) be aged 21 years or older, (ii) reside in, or have been born in, Italy or the Republic of San Marino at the time of participation, (iii) report lifetime use of at least one psychedelic substance, and (iv) complete at least 70% of the survey items. No exclusion criteria were applied based on gender identity, ethnicity, health status, or frequency of psychedelic use.

### 2.2 Study Design, Procedure, and Survey Instrument

The Global Psychedelic Survey 2025 (GPS 2025) is a cross-sectional, web-based study designed to examine patterns of psychedelic use, contextual factors, and associated psychological and health outcomes across diverse international populations. The present analysis focuses on respondents residing in Italy and San Marino who completed the Italian-language version of the survey. The study was developed by a consortium of academic researchers and non-governmental organizations and conducted between May 1st and May 21st, 2025. The study was reviewed by the Health Sciences and Behavioral Sciences Institutional Review Board at the University of Michigan (ID: HUM00268282) and was deemed exempt from ongoing IRB review under EXEMPTION 2(i) and/or 2(ii) at 45 CFR 46.104(d). Data gathering was conducted on Qualtrics (Provo, UT), a HIPAA-compliant electronic data capture system, which was set to anonymize responses and did not collect metadata such as respondents’ IP addresses or location. Participation was anonymous and voluntary, and electronic informed consent was obtained prior to survey access. Survey dissemination relied on a multi-channel, convenience-based recruitment strategy, including social media platforms, newsletters, community networks, and partner organizations specializing in harm reduction and psychedelic education. Standardized digital promotional materials were used to ensure consistency and reduce sampling bias.

In the Italian context, the *Società Italiana di Medicina Psichedelica* (SIMEPSI), an interdisciplinary scientific NGO dedicated to advancing psychedelic research, oversaw the translation, back-translation, and validation of the Italian version of the GPS questionnaire, ensuring linguistic accuracy, cultural appropriateness, and conceptual equivalence with the original instrument. SIMEPSI also coordinated dissemination across Italian-speaking channels, including professional networks, academic and clinical communities, educational initiatives, and online platforms dedicated to psychedelic research and harm reduction.

The questionnaire was administered via the Qualtrics platform and comprised modular sections with adaptive branching logic. For the present analyses, relevant blocks assessed demographic characteristics, prolonged post-psychedelic difficulties, motivations for psychedelic use, self-rated psychedelic experience, perceived stigma related to psychedelic use, and disclosure to healthcare providers.

### 2.3 Variables

Outcome variables (post-acute anxiety and depression) were derived from the survey block addressing difficulties lasting more than 24 hours after the acute effects of psychedelic use had subsided and that respondents attributed to psychedelic use.

Anxiety was operationalized as the presence of anxiety and/or panic attacks persisting beyond the acute phase. Depression was operationalized as persistent feelings of sadness, crying, emptiness, or despair.

For each symptom, an initial item assessed presence and duration on a five-level ordinal scale: 1 = not present; 2 = less than one week; 3 = between one week and one month; 4 = between one month and one year; 5 = longer than one year. Due to adaptive branching, only respondents endorsing symptom presence (response ≥ 2) were subsequently administered items assessing symptom severity and functional interference with daily activities, each rated on a five-level scale from absent (1) to extreme (5).

#### 2.3.1 Binary Symptom Indicators

Binary indicators were derived for each symptom: a value of 1 was assigned to all respondents endorsing symptom presence (response ≥ 2), and 0 to those reporting absence. These binary variables served as outcomes in the primary logistic regression models.

#### 2.3.2 Total Burden Index

To integrate symptom occurrence, persistence, severity, and functional interference into a single continuous measure, a Total Burden (TB) index was constructed for each symptom, bounded between 0 and 1. For respondents who reported symptom absence, TB was assigned a value of zero by definition. For respondents who endorsed symptom presence, all component items were first normalized to the unit interval. Let x ∈ {1, 2, 3, 4, 5} denote the raw ordinal response; the normalized score is:

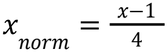

A clinical composite was then computed as the mean of normalized severity and interference, and the TB index was defined as the equally weighted average of the normalized duration and the clinical composite:

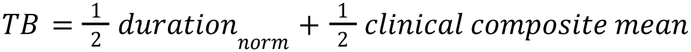

This formulation assigns equal weight to the temporal persistence of the symptom and its acute clinical impact, yielding a composite score that differentiates prolonged, severe, and functionally impairing presentations from brief and mild ones.

#### 2.3.3 Motivational Domain Scores

Motivations for psychedelic use were assessed via a multiple-response item in which participants endorsed all applicable reasons from a list of 15 options. Endorsed responses were assigned a priori to three theoretically distinct domains:

i. therapeutic motivations (problem-focused): treating a mental health condition, treating a physical health condition, reducing the use of another substance, reducing a problematic non-substance-related behavior;
ii. enhancement motivations (growth-focused): increasing general well-being, personal growth or self-exploration, religious or spiritual development, increasing productivity, motivation or creativity, increasing mindfulness, improving relationships;
iii. recreational motivations: enhancing the effects of another substance, recreational use, curiosity, fitting in with others, avoiding boredom.

The response options "I don’t know / no reason" and "Other reason" were excluded from domain scoring.

Because the three domains differ in the number of constituent items, raw endorsement counts were density-corrected prior to further processing. For each domain *d* with *nᵈ* items, the density-corrected score was:

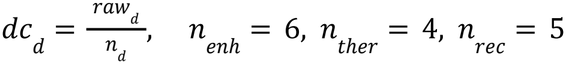

This normalization constrains each domain score to [0, 1] and renders the three domains dimensionally comparable. For each respondent, the total density-corrected sum was:

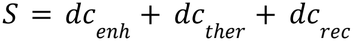

Respondents with S = 0 — indicating exclusive endorsement of "don’t know" or "other" — were excluded from motivational analyses. Compositional proportions were then derived as:

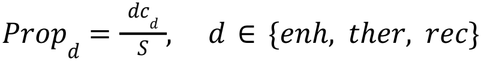

By construction, the three proportions sum to 1 for all retained respondents. To avoid multicollinearity, only enhancement and therapeutic proportions were entered into regression models, with the recreational domain serving as the implicit reference. Post-hoc linear contrasts were used to compare enhancement versus therapeutic domains directly P-values were adjusted using the Benjamini-Hochberg false discovery rate procedure.

A motivational breadth index was computed as:

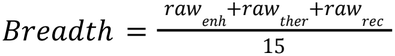

capturing the proportion of all 15 available motivational items endorsed by each respondent, irrespective of domain. This index was included as a covariate to account for motivational diversity.

#### 2.3.4 Covariates

Covariates included: age (years), binary indicator for female sex assigned at birth, self-rated level of psychedelic experience (0-10 scale where 0 = “no experience at all” and 10 = “extremely experienced”), and perceived degree to which social stigma impacts personal psychedelic use (1-5 scale where 1 = “not at all” and 5 = “completely”).

### 2.4 Data Preparation

The adaptive branching structure of the GPS questionnaire introduced distinct patterns of missingness due to both survey non-completion and section non-applicability, resulting in analytic subsamples with varying sample sizes. Accordingly, all models were estimated using complete-case analysis with listwise deletion. Continuous predictors (age, experience, stigma, and breadth) were mean-centered within each subsample. This study was conducted and reported in accordance with the STROBE guidelines for cross-sectional observational studies.

### 2.5 Statistical Analysis

#### 2.5.1 Primary Analysis: Logistic Regression

Two separate binary logistic regression models were estimated for symptom presence (one for each anxiety and depression). Predictors included the enhancement and therapeutic motivational proportions, motivational breadth, age, sex, experience, and stigma.

Odds ratios and 95% confidence intervals were derived from Wald-based estimates. Model fit was assessed using McFadden pseudo-R².

#### 2.5.2 Secondary Analysis: OLS Regression

Predictors of the continuous Total Burden index were examined using two parallel OLS models with the same predictor set. Heteroskedasticity-consistent (HC3) standard errors were used due to the presence of zero-inflation. Model performance was evaluated using R² and adjusted R².

#### 2.5.3 Sensitivity Analysis

To assess robustness to the equal-weighting assumption in the TB index, alternative schemes (60/40 and 40/60 duration-clinical weighting) were tested. All OLS models were re-estimated under each scheme. Convergence of significant predictors across configurations was taken as evidence against parameterization bias.

#### 2.5.4 Supplementary Analyses

Construct validity of the motivational domain scores was assessed by stratifying respondents by whether they reported using psychedelics to treat a mental health condition. Between-group differences in motivational proportions and breadth were tested using Mann-Whitney U tests with rank-biserial correlation. A chi-square test assessed differences in endorsement of at least one therapeutic motivational item.

To examine convergent validity of the TB indices, Spearman rank correlations were computed between TB anxiety and Generalized Anxiety Disorder-7 (GAD-7) scores (Spitzer et al., 2006), and between TB depression and Patient Health Questionnaire-8 (PHQ-8) scores (Kroenke et al., 2009). The GAD-7 and PHQ-8 are, respectively, self-report measures of anxiety and depressive symptoms at the time of assessment. Between-group comparisons on TB by clinical caseness (GAD-7 ≥ 10; PHQ-8 ≥ 10) were tested using Mann-Whitney U with rank-biserial r as effect size.

Associations between perceived impact of social stigma on psychedelic use and disclosure of psychedelic use to primary healthcare providers were examined. Perceived stigma impact was assessed on a 5-point scale ranging from 1 (“not at all”) to 5 (“completely”). Respondents reporting regular contact with a primary healthcare provider were asked whether they had discussed psychedelic use with that provider. Associations were tested using chi-square tests across three stigma-impact levels (low = 1, moderate = 2–3, high = 4–5), Mann–Whitney U tests comparing disclosers and non-disclosers on continuous stigma-impact scores, and Spearman rank correlations between disclosure status and stigma-impact score.

The significance threshold was set at α = .05 for all inferential tests. Multicollinearity diagnostics were conducted for all regression models using Variance Inflation Factors (VIFs).

## 3. Results

### 3.1 Sample Characteristics

Of the 731 respondents in the Italy/San Marino subsample, 195 did not reach the post-acute difficulties block and were excluded. Of the remaining 536 participants, 2 were excluded from the anxiety and depression models due to exclusive endorsement of "don’t know" or "other" as motivational responses. For depression, 2 further respondents were excluded because they endorsed symptom presence but had missing severity or interference data.

The sample was predominantly male (*N =* 329, 61.6%), with a mean age of 37.5 years (SD, 11.0), moderate self-rated psychedelic experience (mean, 5.99/10 [SD, 2.34]), and low perceived stigma (mean, 1.95 [SD, 1.18]).

The final analytic samples comprised 534 respondents for anxiety (73.1%) and 532 for depression (72.8%). Within the overlapping sample, 81 participants (15.2%) screened positive for both conditions, 18 (3.4%) for anxiety only, 118 (22.2%) for depression only, and 315 (59.2%) for neither.

Post-acute anxiety was endorsed by 99 respondents (18.5%; *N* = 534). and post-acute depression by 199 (37.4%; *N* = 532). In the full analytic subsamples, including respondents with TB = 0, mean anxiety burden was 0.07 (SD, 0.17; median, 0.00) and mean depression burden was 0.11 (SD, 0.19; median, 0.00), reflecting a high proportion of symptom-absent cases. Among respondents reporting symptoms, TB was 0.37 (SD, 0.22; median, 0.25) for anxiety and 0.30 (SD, 0.20; median, 0.25) for depression.

Motivational profile for anxiety was dominated by enhancement motivations (*Prop Enh*, mean, 0.56 [SD = 0.24]; [IQR, 0.45, 0.68]), followed by recreational motivations (*Prop Rec*, mean, 0.33 [SD, 0.25]; [IQR, 0.15–0.44]), and therapeutic motivations (*Prop Ther*, mean, 0.11 [SD, 0.19]; [IQR, 0.00–0.22]). Mean motivational breadth was 0.35 (SD, 0.16), corresponding to approximately 5 of 15 endorsed items.

### 3.2 Primary Analysis: Predictors of Symptom Presence

#### 3.2.1 Anxiety Presence

In logistic regression (*N* = 534) model fit was modest (McFadden pseudo-*R*², 0.042). Three predictors were significant at α = .05.

Regarding motivational proportions, higher enhancement motivation was associated with lower odds of anxiety presence relative to a recreational profile (OR, 0.28, 95% CI [0.09, 0.83]; z = −2.29; p = .022), although this association did not survive FDR correction (p FDR = .066).

Therapeutic motivation was not associated with anxiety relative to recreational (OR, 0.92; 95% CI [0.24, 3.56]; z = −0.12; p = .907; p FDR = .907), nor did enhancement and therapeutic motivations differ significantly (OR, 0.30; 95% CI [0.07, 1.18]; z = −1.72; p = .086; p FDR = .129).

Greater motivational breadth was associated with higher odds of anxiety (OR, 7.86; 95% CI [1.66, 37.1]; z = 2.60; p = .009). Higher perceived impact of stigma was also associated with increased odds, such that each one-unit increase on the stigma scale corresponded to an approximately 20% increase in odds (OR, 1.20; 95% CI [1.00, 1.45]; z = 1.98; p = .048).

Age, sex, and self-rated psychedelic experience were not associated with anxiety. Full model results are presented in Supplementary Table 1 in Online Resource 1.

#### 3.2.2 Depression Presence

In logistic regression (*N* = 532), model fit was modest (McFadden pseudo-R², 0.070) and higher than that observed for anxiety. Five predictors were significant at α = .05.

Regarding motivational proportions, higher enhancement motivation was associated with lower odds of depression relative to a recreational profile (OR, 0.24; 95% CI [0.10, 0.58]; z = −3.21; p = .001), surviving FDR correction (p FDR = .004).

Therapeutic proportion was not associated with depression relative to recreational (OR, 0.48; 95% CI [0.15, 1.55]; z = −1.23; p = .221; p FDR = .256), nor did enhancement and therapeutic motivations differ (OR, 0.50; 95% CI [0.15, 1.64]; z = −1.14; p = .256; p FDR = .256).

Older age was associated with lower odds, corresponding to an approximately 3% reduction in odds per year (OR, 0.97; 95% CI [0.95, 0.99]; z = −3.21; p = .001). Female sex was associated with 67% higher odds (OR = 1.67; 95% CI [1.14, 2.45]; z = 2.65; p = .008). Greater motivational breadth was associated with higher odds (OR, 4.04; 95% CI [1.08, 15.1]; z = 2.07; p = .038). Higher perceived impact of stigma was also associated with increased odds, such that each one-unit increase on the stigma scale corresponded to an approximately 20% increase in odds (OR, 1.20; 95% CI [1.02, 1.41]; z = 2.25; p = .025).

Self-rated psychedelic experience was not associated with depression. Full model results are presented in Supplementary Table 2 in Online Resource 1.

The adjusted logistic regression models identified distinct predictors of post-acute anxiety and depression presence. Figure 1 summarizes the odds ratios and 95% confidence intervals for motivational variables and covariates across both outcomes, allowing direct comparison of shared and outcome-specific associations.

**Figure 1.**
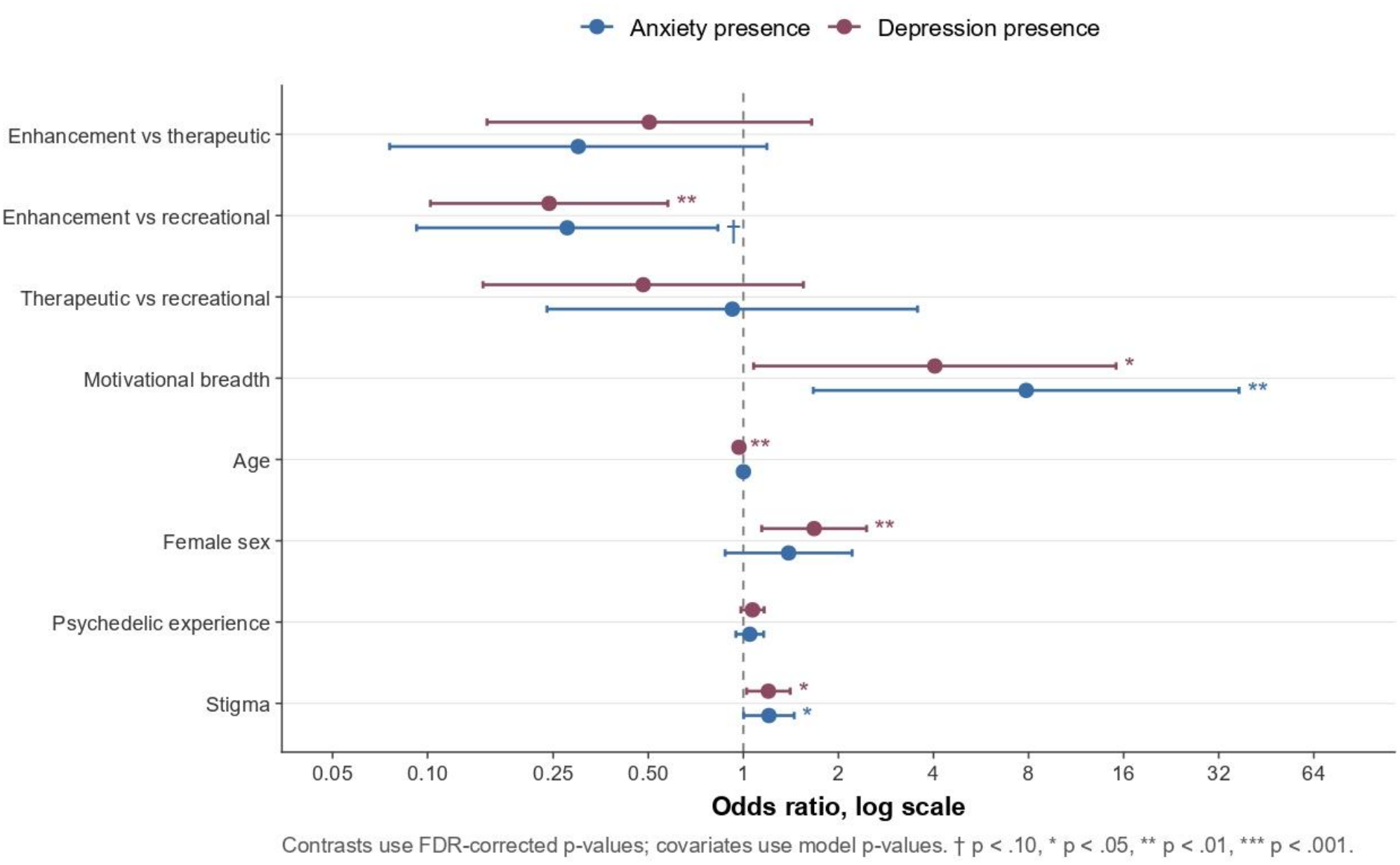
Predictors of post-acute anxiety and depression presence. Odds ratios and 95% confidence intervals from logistic regression models predicting post-acute anxiety and depression presence. Values below 1 indicate lower odds of symptom presence, whereas values above 1 indicate higher odds. Continuous predictors were mean-centered. Motivational variables were modeled compositionally, with recreational motivations as the reference category.

### 3.3 Secondary Analysis: Predictors of Total Burden

Adjusted OLS models were estimated for anxiety and depression Total Burden to assess post-acute symptom severity beyond binary presence. **Figure 2** summarizes β coefficients with HC3 robust 95% confidence intervals for motivational variables and covariates across both outcomes.

**Figure 2.**
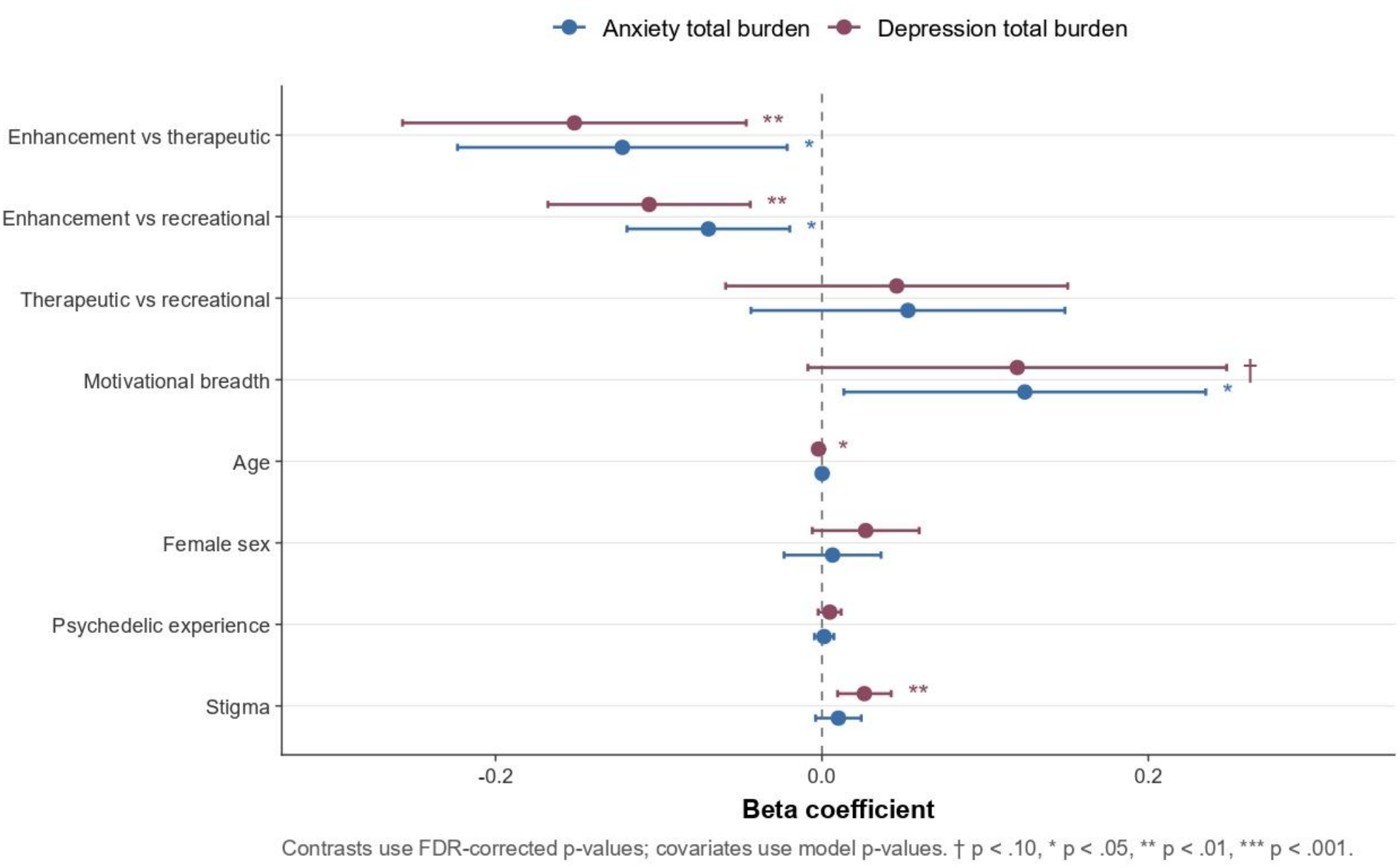
Predictors of post-acute anxiety and depression total burden. Beta coefficients and HC3 robust 95% confidence intervals from OLS regression models predicting Total Burden for post-acute anxiety and depression. Negative coefficients indicate lower total burden, whereas positive coefficients indicate higher total burden. Continuous predictors were mean-centered. Motivational variables were modeled compositionally, with recreational motivations as the reference category.

#### 3.3.1 Anxiety Burden

The OLS model for anxiety TB (*N* = 534) was statistically significant (F(7, 526) = 3.49, *p* = .001; *R*² = 0.041; adjusted *R*² = 0.029).

Regarding motivational proportions, higher enhancement motivation was associated with lower anxiety burden relative to a recreational profile (β = −0.070; HC3 SE = 0.026; t = −2.73; p = .006), remaining significant after FDR correction (p FDR = .019). Therapeutic motivation was not associated with anxiety burden relative to recreational (β = 0.053; SE = 0.049; t = 1.07; p = .283; p FDR = .283). Enhancement motivation was also associated with lower anxiety burden relative to therapeutic motivation (β = −0.122; SE = 0.052; t = −2.37; p = .018; p FDR = .026).

Greater motivational breadth was associated with anxiety burden (β = 0.124; SE = 0.057; t = 2.20; p = .028), indicating higher TB with broader motivational profiles, regardless of domain composition.

Age, sex, psychedelic experience, and stigma were not associated with anxiety burden. Full model results are reported in Supplementary Table 3 in Online Resource 1.

#### 3.3.2 Depression Burden

The depression TB model (*N* = 532) explained substantially more variance (*R*² = 0.098: adjusted *R*² = 0.086; F(7, 524) = 8.48). Three predictors were significant at α = .05.

Regarding motivational proportions, higher enhancement motivation was associated with lower depression burden relative to a recreational profile (β = −0.106; HC3 SE = 0.032; t = −3.35; p .0008), surviving FDR correction (p FDR = .002).

Therapeutic motivation was not associated with depression burden relative to recreational (β = 0.046; SE = 0.054; t = 0.86; p = .392; p FDR = .392). Enhancement motivation was also associated with lower depression burden relative to therapeutic motivation (β = −0.152; SE = 0.054; t = −2.82; p = .005; p FDR = .007).

Older age was associated with lower depression burden, corresponding to approximately a 0.02 decrease per decade (β = −0.002; SE = 0.001; t = −2.50; p = .012). Higher perceived impact of stigma was associated with higher depression burden, corresponding to a 0.026 increase in TB per unit increase (β = 0.026; SE = 0.008; t = 3.11; p = .002).

Motivational breadth was not significantly associated with depression burden (β = 0.120; SE = 0.066; t = 1.83; p = .067). Sex and self-rated psychedelic experience were not associated with the outcome. Full results are reported in Supplementary Table 4 in Online Resource 1.

### 3.4 Sensitivity Analysis

Results were robust to alternative TB weighting schemes. Across the 40/60, 50/50, and 60/40 duration-to-clinical weightings, the same predictors remained statistically significant in both logistic and OLS models, with stable effect size estimates and p-values. The equal-weighting parameterization did not materially influence the pattern of findings. Full results for alternative weighting schemes are reported in Supplementary Tables 5-6 in Online Resource 1.

### 3.5 Supplementary Analyses

Supplementary analyses supported the construct validity of the motivational domains: respondents reporting psychedelic use for treatment of a mental health condition showed higher therapeutic motivational proportions and lower enhancement and recreational proportions than respondents not reporting treatment-related use (p < .001). TB indices showed small but statistically significant positive associations with symptom measures administered at the time of assessment, with correlations of ρ = 0.23 for anxiety TB with GAD-7 and ρ = 0.28 for depression TB with PHQ-8. Among respondents reporting regular contact with a primary healthcare provider, disclosure of psychedelic use did not differ significantly across levels of perceived stigma impact (χ²(2) = 0.91; p = .636). Full results are reported in Supplementary Results in Online Resource 1.

## 4. Discussion

The present study examined associations between motivational composition, motivational breadth, self-rated psychedelic experience, and perceived stigma with post-acute anxiety and depressive outcomes in a naturalistic sample of psychedelic users in Italy, based on the Italian subsample of the Global Psychedelic Survey 2025. Several key findings emerged.

First, enhancement-oriented motivations were consistently associated with a lower likelihood and reduced burden of depressive outcomes, and with reduced anxiety burden. Second, greater motivational breadth was associated with increased likelihood and severity of post-acute anxiety and depression. Third, higher perceived impact of stigma on personal psychedelic use was associated with increased likelihood of both anxiety and depression, as well as greater depressive burden. Finally, demographic factors showed selective associations, with older age associated with lower odds of depression and female sex being associated with higher odds of depressive outcomes. Taken together, these findings support the hypothesis that motivational context is a relevant correlate of post-acute psychedelic outcomes in real-world settings. Within the *Set and Setting* framework, motivations can be conceptualized as a core component of “set,” influencing expectations, attentional focus, and meaning-making during and after psychedelic experiences (Carhart-Harris et al., 2018; Hartogsohn, 2024).

The observed association between enhancement-oriented motivations and more favorable self-rated outcomes is consistent with expectancy-based models of psychedelic effects (Studerus et al., 2012; Aday et al., 2022; Zeifman et al., 2025), suggesting that individuals engaging in psychedelics for personal growth, well-being, or self-exploration may do so within more intentional and structured contexts. Such contexts may involve greater engagement in preparation, clearer expectations, more supportive interpersonal or environmental settings, and increased engagement in post-experience reflection or integration practices, all of which have been identified as key determinants of psychedelic outcomes (Carhart-Harris et al., 2018). In contrast, the absence of a comparable protective effect for therapeutic motivations suggests that self-directed attempts at symptom management may not confer the same benefits observed in controlled clinical settings (Reiff et al., 2020; Davis et al., 2021; Raison et al., 2023), potentially due to differences in professional support, preparation, and/or integration processes. However, given the cross-sectional nature of the dataset and the reliance on self-rated outcomes, this interpretation should remain cautious. Individuals reporting therapeutic motivations may have had poorer baseline mental health or greater pre-existing vulnerability to anxiety and depression, which could increase their susceptibility to post-acute symptoms independently of the psychedelic experience itself.

This possibility is consistent with the significant but modest correlations between TB indices and concurrent psychopathology measures, which suggest only limited overlap between retrospectively reported post-acute burden and current psychological state. These two constructs therefore do not appear to be redundant, indicating that TB captures variance not reducible to general current psychological distress. Prospective designs with pre-use baseline assessments are needed to clarify whether therapeutic motivation, baseline psychopathology, and post-acute burden reflect causal, vulnerability-related, or partially independent processes.

Motivational breadth showed a clear and consistent association with outcomes. Broader endorsement of motivations was consistently associated with higher likelihood of symptom presence and greater burden. This association was independent of motivational composition, suggesting that breadth captures a distinct dimension of use. One interpretation is that motivational breadth indexes a degree of heterogeneity or diffuseness in use intentions, potentially corresponding to less structured patterns of engagement with psychedelic substances. This is consistent with prior work indicating that variability in expectations and contextual factors contributes to heterogeneous outcomes in naturalistic use (Golden et al., 2022; Evans et al., 2023). From this perspective, individuals endorsing a wider range of motivations may be more likely to engage in contextually variable use, which may increase exposure to adverse experiences and complicate post-acute integration. Motivational breadth may therefore represent a marker of vulnerability in naturalistic settings and warrants further investigation as a potential target for harm reduction strategies (Basedow & Kuitunen-Paul, 2022).

Perceived impact of stigma on personal psychedelic use was also associated with outcomes, underscoring the importance of socio-cultural context. Higher perceived impact of stigma was associated with increased likelihood of anxiety and depression, as well as greater depressive burden. It should be noted that this measure does not capture the perceived level of stigma per se, but rather the degree to which stigma influences personal use behavior; a distinction that implies individual differences in resilience as a potential moderating factor. Those more affected by stigma in their use behavior may also be more vulnerable to psychological burden, while those who maintain their use despite perceived stigma may possess coping resources. These findings are consistent with theoretical models conceptualizing stigma as a structural determinant of health (Quinn & Chaudoir, 2009), operating through mechanisms such as concealment (Quinn et al., 2017), internalized negative beliefs, and reduced access to supportive resources (Hunter et al., 2017; Luderer et al., 2026). In the context of psychedelic use within a restrictive regulatory environment, stigma may exacerbate psychological distress by limiting opportunities for social processing and professional support following challenging experiences (Žuljević et al., 2024a; Žuljević et al., 2024b). However, the perceived impact of stigma on personal psychedelic use was not significantly associated with disclosure to healthcare providers, despite a trend in the expected direction. Disclosure may depend less on stigma impact and more on practical considerations such as trust in the provider, perceived clinical relevance of psychedelic use, or the provider’s perceived familiarity with the topic. Additionally, disclosure rates were low across all stigma levels (ranging from 29% in the low-stigma group to 23% in the high-stigma group), suggesting that structural barriers to open communication about psychedelic use in clinical settings may represent an independent obstacle to help-seeking, beyond stigma impact alone.

Demographic associations were also outcome-specific. Older age was associated with lower likelihood and reduced burden of depressive outcomes, while female sex was associated with higher odds of depression, but not with burden or anxiety outcomes. In contrast, self-rated psychedelic experience was not associated with any outcome, suggesting that subjective familiarity with these substances may not be sufficient to mitigate risk in the absence of other protective factors.

## 5. Limitations

The study has several limitations that should temper interpretation.

First, the Total Burden index is not a validated psychometric instrument. It was developed specifically for the present analysis to integrate symptom presence, duration, severity, and functional interference into a single continuous metric. Although results were robust across alternative weighting schemes, the index remains study-specific and may not be directly comparable across other questionnaires or datasets. While its conceptual rationale—integrating temporal persistence with clinical severity and functional impact—is defensible, the scoring approach requires further validation. As GAD-7 and PHQ-8 reflect current psychological state rather than pre-use baseline functioning, the direction of the observed associations with TB cannot be established from the present data.

Second, the survey did not allow respondents to anchor post-acute symptoms to a specific psychedelic experience. As a result, adverse outcomes could not be linked to the precise substance used, dose, frequency of use, acute experience, preparation, social context, physical environment, or integration practices surrounding the episode in which symptoms emerged. Accordingly, analyses were limited to broad motivational and stigma-related associations and could not identify set-and-setting preceding anxiety or depressive symptoms onset.

Third, the sample was self-selected, non-representative, and primarily recruited through digital channels. Recruitment via psychedelic organizations, educational networks, and harm-reduction communities may have preferentially reached individuals with prior exposure to psychedelics or more favorable attitudes toward psychedelics.

Future research should prioritize longitudinal designs, representative sampling within Italy, prospective assessment of psychedelic episodes, and, where feasible, pharmacologically verified exposure. The development and validation of multidimensional measures of post-acute burden, as well as structured psychiatric assessments, are also needed. Linking adverse outcomes to specific psychedelic experiences—including substance, dose, set, setting, acute challenges, preparation, and integration—wìill be critical for clarifying mechanisms of risk and resilience in naturalistic use.

## 6. Conclusions

In this naturalistic Italian sample, post-acute psychological difficulties were associated with both motivational structure and socio-cultural context. More structured, enhancement-oriented motivational profiles were linked to more favorable outcomes, whereas broader and more heterogeneous motivations were associated with greater psychological burden. These findings support a context-sensitive framework in which psychedelic outcomes reflect not only pharmacological effects, but also the interplay between motivational organization, interpretive processes, and socio-cultural environment.

## 7. Declarations

### Ethics approval

The study was reviewed by the Health Sciences and Behavioral Sciences Institutional Review Board at the University of Michigan (ID: HUM00268282) and was deemed exempt from ongoing IRB review under EXEMPTION 2(i) and/or 2(ii) at 45 CFR 46.104(d). The study was conducted in accordance with applicable ethical standards and the principles of the Declaration of Helsinki.

### Consent to participate

Electronic informed consent was obtained from all participants prior to survey access.

### Consent to publish

The manuscript does not contain identifiable individual participant data, images, or case material.

### Data availability

The dataset was collected as part of the Global Psychedelic Survey 2025 through the University of Michigan. The datasets generated and/or analysed during the current study are not publicly available to ensure we meet our commitments to participant privacy, confidentiality and anonymity. The GPS 2025 team has developed a formal data request process, and the data will be made available upon reasonable request via this process.

### Code availability

The analysis code is available from the corresponding author upon request.

### Use of AI and AI-Assisted Technologies

Artificial intelligence tools, including large language models, were used for language editing and translation support during manuscript preparation. All scientific content, analyses, interpretation, and final wording were reviewed and approved by the authors, who take full responsibility for the content of the manuscript.

## Data Availability

All data produced in the present study are available upon reasonable request to the authors

## Acknowledgements

We thank the global community of academics, researchers, and NGOs who contributed to GPS2025, as well as the thousands of people worldwide who shared their experiences and expertise with psychedelics. Their contributions were essential to this work.

## Author Contributions

A.L.J. Writing—review & editing, Writing— original draft, Conceptualization, Visualization, Data Analysis; B.D.B. Writing—review & editing, Writing—original draft, Conceptualization; A.J. Writing—review & editing, Writing—original draft, Conceptualization; L.C.: Writing—review & editing, Writing— original draft, Conceptualization; F.F. Writing—review & editing, Visualization; A.A. Writing—review & editing, Writing—original draft, Conceptualization; D.K. Conceptualization, Investigation, Methodology, Project administration, Writing - review & editing; J.S.A. Conceptualization, Investigation, Methodology, Project administration, Writing - review & editing; S.L. Conceptualization, Investigation, Methodology, Project Administration, Supervision, Writing—review & editing; P.L. Conceptualization, Investigation, Methodology, Data Curation, Project Administration, Supervision, Writing - review & editing, Funding Acquisition; M.B. Writing—review & editing, Writing—original draft, Conceptualization, Coordinator of the Italian section of the Global Psychedelic Survey 2025.

