## supplementary table 1 for "Motivation, stigma and post-acute psychological outcomes after psychedelic use: insights from the Italian Global Psychedelic Survey 2025"

### ***1 Motivational Domain Validation***

Among 727 respondents with valid motivational data, 144 (19.8%) reported psychedelic use for treatment of a mental health condition, and 583 (80.2%) did not.

Between-group comparisons strongly supported construct validity of motivational domains. Therapeutic proportion was higher in the treatment group (median, 0.31; IQR, 0.23–0.41) than in the no-treatment group (median, 0.00; IQR, 0.00–0.00; Mann-Whitney U = 6412; p < .001; r = 0.85). Enhancement proportion was lower in the treatment group (median, 0.48 vs 0.56; IQR, 0.40–0.56 vs 0.45–0.69; U = 53860; p < .001; rank-biserial r = −0.28), as was recreational proportion (median, 0.21 vs 0.38; IQR, 0.11–0.29 vs 0.21–0.55; U = 61789; p < .001; rank-biserial r = −0.47), compared to no-treatment group (Supplementary Figures 1 in Online Resource 1).

Cross-tabulation confirmed that all treatment-group respondents (144/144) endorsed at least one therapeutic motivational item, versus 17.5% (102/583) in the no-treatment group (χ²(1) = 347.4; p < .0001).

### ***2 Convergent Validity of Total Burden Indices***

TB indices showed small but statistically significant positive associations with concurrent psychopathology measures. Spearman correlations were ρ = 0.23 (p < .001) between TB anxiety and GAD-7, and ρ = 0.28 (p < .001) between TB depression and PHQ-8. Respondents in clinical range on the GAD-7 (≥ 10; n = 93, 17.4%) showed higher anxiety TB (mean = 0.13, SD = 0.23) than sub-threshold respondents (mean = 0.05, SD = 0.15; rank-biserial r = 0.17, p < .001); the same pattern was observed for PHQ-8 clinical caseness (≥ 10; n = 89, 16.7%), with higher depression TB (mean = 0.26, SD = 0.28) relative to sub-threshold respondents (mean = 0.08, SD = 0.15; r = 0.36, p < .001).

### ***3 Stigma and Healthcare Disclosure***

The stigma-disclosure analysis was restricted to the 248 respondents (34% of the total sample; *N =* 731) who reported regular contact with a primary healthcare provider and for whom disclosure status was available. Of these, 66 (26.6%) reported disclosing psychedelic use to the provider, whereas 182 (73.4%) did not.

Disclosure proportions varied minimally across perceived stigma impact: 29.3% (36/123) in the low-stigma impact group (score = 1), 24.4% (21/86) in the moderate-stigma impact group (scores 2–3), and 23.1% (9/39) in the high-stigma impact group (scores 4–5). This decreasing trend was not statistically significant (χ²(2) = 0.91; p = .636). Consistently, stigma-impact scores did not differ between disclosers and non-disclosers (U = 6387; p = .412). Results are illustrated in Supplementary Figure 2 in Online Resource 1.
