## supplementary table 2 for "Motivation, stigma and post-acute psychological outcomes after psychedelic use: insights from the Italian Global Psychedelic Survey 2025"

### **SUPPLEMENTARY FIGURES**

**Figure S1**

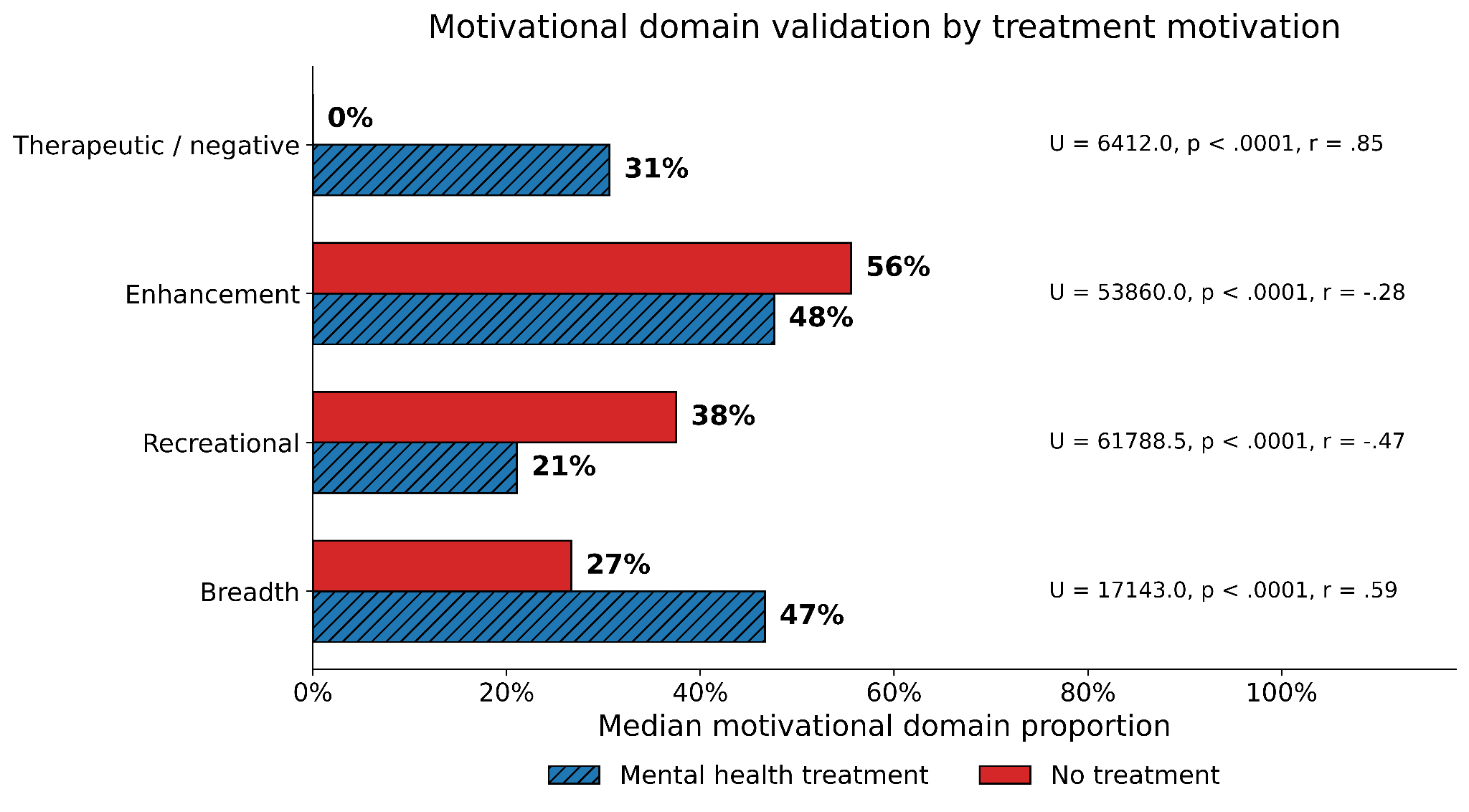

***Supplementary Figure 1. Motivational domain validation by treatment motivation.***
*Median motivational-domain proportions are shown for respondents with and without mental health treatment motivation. Treatment-motivated respondents showed higher therapeutic/negative and breadth motivation, whereas respondents without treatment motivation showed higher enhancement and recreational motivation. Mann–Whitney U statistics, p values, and effect sizes are reported for each domain.*

**Figure S2**

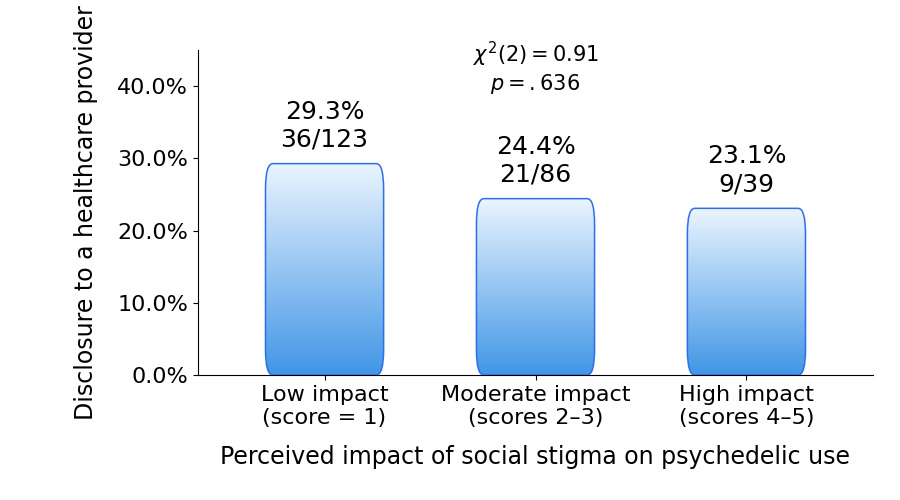

***Supplementary Figure 2. Psychedelic-use disclosure to primary healthcare providers by perceived impact of social stigma on psychedelic use.*** *Bars show the percentage of respondents who disclosed psychedelic use to their primary healthcare provider across low-, moderate-, and high-impact groups. Disclosure proportions decreased slightly across increasing stigma-impact levels, but this association was not statistically significant, χ²(2) = 0.91, p = .636.*
