## supplementary table 3 for "Motivation, stigma and post-acute psychological outcomes after psychedelic use: insights from the Italian Global Psychedelic Survey 2025"

### **SUPPLEMENTARY TABLES**

**Supplementary Table 1**

*Logistic Regression: Predictors of Post-Acute Symptom Presence (Primary Analysis) in Anxiety (N = 534), Pseudo-R² = 0.042,*

| **Variable** | **β (SE)** | **p** | **p FDR** | **OR [95% CI]** |
| --- | --- | --- | --- | --- |
| Prop Enh vs Prop Rec | −1.285 (0.561) | **.022** | .065 | 0.28 [0.09, 0.83] |
| Prop Ther vs Prop Rec | −0.081 (0.689) | .907 | .907 | 0.92 [0.24, 3.56] |
| Prop Enh vs Prop Ther | -1.204  (0.701) | .086 | .129 | 0.30 [0.08, 1.13] |
| *Breadth* | *2.062 (0.792)* | *.009* |  | *7.86 [1.66, 37.1]* |
| *Age* | *−0.000 (0.012)* | *.995* |  | *1.00 [0.98, 1.02]* |
| *Female* | *0.330 (0.236)* | *.163* |  | *1.39 [0.88, 2.21]* |
| *Experience* | *0.046 (0.052)* | *.369* |  | *1.05 [0.95, 1.16]* |
| *Stigma* | *0.186 (0.094)* | *.048* |  | *1.20 [1.00, 1.45]* |

**Note**. Continuous predictors (age, experience, stigma, breadth) are mean-centered. β = unstandardized logistic coefficient. OR = odds ratio. Significant predictors (p < .05) in bold.

**Supplementary Table 2**

*Logistic Regression: Predictors of Post-Acute Symptom Presence (Primary Analysis) in Depression (N = 532), Pseudo-R² = 0.070*

| **Variable** | **β (SE)** | **p** | **p FDR** | **OR [95% CI]** |
| --- | --- | --- | --- | --- |
| Prop Enh vs Prop Rec | −1.417 (0.442) | **.001** | **.004** | 0.24 [0.10, 0.58] |
| Prop Ther vs Prop Rec | −0.730 (0.596) | .221 | .481 | 0.48 [0.15, 1.55] |
| Prop Enh vs Prop Ther | -0.686  (0.603) | .255 | .503 | 0.50 [0.15, 1.64] |
| *Breadth* | *1.396 (0.674)* | *.038* |  | *4.04 [1.08, 15.1]* |
| *Age* | *−0.032 (0.010)* | *.001* |  | *0.97 [0.95, 0.99]* |
| *Female* | *0.516 (0.195)* | *.008* |  | *1.67 [1.14, 2.45]* |
| *Experience* | *0.066 (0.043)* | *.124* |  | *1.07 [0.98, 1.16]* |
| *Stigma* | *0.182 (0.081)* | *.025* |  | *1.20 [1.02, 1.41]* |

**Note**. Continuous predictors (age, experience, stigma, breadth) are mean-centered. β = unstandardized logistic coefficient. OR = odds ratio. Significant predictors (p < .05) in bold. Significant predictors (p < .05) in bold.

**Supplementary Table 3**

*OLS Regression: Predictors of Total Burden Index (Secondary Analysis) in Anxiety (N = 534), R² = 0.041, F(7, 526) = 3.49*

| **Variable** | **β (SE)** | **t** | **p** | **p FDR** | **95% CI** |
| --- | --- | --- | --- | --- | --- |
| Prop Enh vs Prop Rec | −0.070 (0.026) | −2.73 | **.006** | **.018** | [−0.120, −0.020] |
| Prop Ther vs Prop Rec | 0.053 (0.049) | 1.07 | .283 | .283 | [−0.044, 0.149] |
| Prop Enh vs Prop Ther | -0.122  (0.052) | -2.37 | **.018** | **.026** | [−0.223, -0.021] |
| *Breadth* | *0.124 (0.057)* | *2.20* | *.028* |  | *[0.013, 0.235]* |
| *Age* | *0.000 (0.001)* | *0.17* | *.869* |  | *[−0.001, 0.002]* |
| *Female* | *0.007 (0.015)* | *0.43* | *.669* |  | *[−0.023, 0.036]* |
| *Experience* | *0.001 (0.003)* | *0.43* | *.668* |  | *[−0.005, 0.007]* |
| *Stigma* | *0.010 (0.007)* | *1.42* | *.156* |  | *[−0.004, 0.024]* |

**Note**. HC3 heteroskedasticity-consistent standard errors. Continuous predictors mean-centered on the analytic subsample. Significant predictors (p < .05) in bold.

**Supplementary Table 4**

*OLS Regression: Predictors of Total Burden Index (Secondary Analysis) in Depression (N = 532)*

| **Variable** | **β (SE)** | **p** | **p FDR** | **95% CI** |
| --- | --- | --- | --- | --- |
| Prop Enh vs Prop Rec | −0.106 (0.032) | **.0008** | **.002** | [−0.168, −0.044] |
| Prop Ther vs Prop Rec | 0.046 (0.054) | .392 | .392 | [−0.059, 0.151] |
| Prop Enh vs Prop Ther | -0.152  (0.054) | **.005** | **.007** | [−0.257, −0.046] |
| Breadth | 0.120 (0.066) | .067 |  | [−0.009, 0.248] |
| Age | −0.002 (0.001) | .012 |  | [−0.004, 0.000] |
| Female | 0.027 (0.017) | .109 |  | [−0.006, 0.060] |
| Experience | 0.005 (0.004) | .188 |  | [−0.002, 0.012] |
| Stigma | 0.026 (0.008) | .002 |  | [0.010, 0.042] |

**Note**. HC3 heteroskedasticity-consistent standard errors. Continuous predictors mean-centered on the analytic subsample. Significant predictors (p < .05) in bold.

**Supplementary Table 5**
 *OLS Regression: Predictors of Total Burden Index (Secondary Analysis) in Anxiety*

| **Variable** | **β (SE)** | **t** | **p** | **p FDR** | **95% CI** |
| --- | --- | --- | --- | --- | --- |
| **Weights 60/40 (Duration 60%, Clinical 40%)** *N = 534, R² = 0.040, adjusted R² = 0.028, F(7, 526) = 3.40, p = .001* | | | | | |
| Prop Enh vs Prop Rec | −0.071  (0.026) | −2.78 | **.005** | **.016** | [−0.122, −0.021] |
| Prop Ther vs Prop Rec | 0.051  (0.051) | 1.00 | .316 | .316 | [−0.049, 0.151] |
| Prop Enh vs Prop Ther | −0.123  (0.054) | −2.29 | **.022** | **.034** | [−0.228, −0.018] |
| *Breadth* | *0.129*  *(0.059)* | *2.20* | ***.028*** |  | *[0.014, 0.244]* |
| *Age* | *0.000*  *(0.001)* | *0.16* | *.874* |  | *[−0.001, 0.002]* |
| *Female* | *0.007*  *(0.016)* | *0.42* | *.672* |  | *[−0.024, 0.037]* |
| *Experience* | *0.002*  *(0.003)* | *0.51* | *.612* |  | *[−0.004, 0.008]* |
| *Stigma* | *0.010*  *(0.007)* | *1.39* | *.164* |  | *[−0.004, 0.024]* |
| **Weights 40/60 (Duration 40%, Clinical 60%)** *N = 534, R² = 0.042, adjusted R² = 0.029, F(7, 526) = 3.56, p < .001* | | | | | |
| Prop Enh vs Prop Rec | −0.068  (0.025) | −2.67 | **.008** | **.021** | [−0.118, −0.018] |
| Prop Ther vs Prop Rec | 0.054  (0.047) | 1.15 | .252 | .252 | [−0.039, 0.147] |
| Prop Enh vs Prop Ther | −0.122  (0.050) | −2.46 | **.014** | **.021** | [−0.219, −0.025] |
| *Breadth* | 0.120  (0.055) | 2.18 | **.029** |  | *[0.012, 0.227]* |
| *Age* | 0.000  (0.001) | 0.17 | .865 |  | *[−0.001, 0.002]* |
| *Female* | 0.006  (0.015) | 0.43 | .667 |  | *[−0.023, 0.036]* |
| *Experience* | 0.001  (0.003) | 0.35 | .728 |  | *[−0.005, 0.007]* |
| *Stigma* | 0.010  (0.007) | 1.43 | .152 |  | *[−0.004, 0.024]* |

**Note.** HC3 heteroskedasticity-consistent standard errors. Continuous predictors mean-centered on the analytic subsample;. All VIFs ≤ 1.59. Significant predictors (p < .05) in bold.

**Supplementary Table 6**
 *OLS Regression: Predictors of Total Burden Index (Secondary Analysis) in Depression*

| **Variable** | **β (SE)** | **t** | **p** | **p FDR** | **95% CI** |
| --- | --- | --- | --- | --- | --- |
| **Weights 60/40 (Duration 60%, Clinical 40%)** *N = 532, R² = 0.096, adjusted R² = 0.084, F(7, 524) = 8.33, p < .001* | | | | | |
| Prop Enh vs Prop Rec | −0.105  (0.032) | −3.33 | **.001** | **.003** | [−0.167, −0.043] |
| Prop Ther vs Prop Rec | 0.048  (0.055) | 0.88 | .379 | .379 | [−0.060, 0.156] |
| Prop Enh vs Prop Ther | −0.154  (0.056) | −2.77 | **.006** | **.009** | [−0.262, −0.045] |
| *Breadth* | *0.118*  *(0.067)* | *1.78* | *.075* |  | *[−0.012, 0.249]* |
| *Age* | *−0.002*  *(0.001)* | *−2.57* | ***.010*** |  | *[−0.004, −0.001]* |
| *Female* | *0.026*  *(0.017)* | *1.56* | *.119* |  | *[−0.007, 0.060]* |
| *Experience* | *0.005*  *(0.004)* | *1.32* | *.188* |  | *[−0.002, 0.012]* |
| *Stigma* | *0.025*  *(0.008)* | *3.01* | ***.003*** |  | *[0.009, 0.041]* |
| **Weights 40/60 (Duration 40%, Clinical 60%)** *N = 532, R² = 0.099, adjusted R² = 0.087, F(7, 524) = 8.57, p < .001* | | | | | |
| Prop Enh vs Prop Rec | −0.107  (0.032) | −3.34 | **.001** | **.003** | [−0.169, −0.044] |
| Prop Ther vs Prop Rec | 0.043  (0.052) | 0.83 | .408 | .408 | [−0.059, 0.146] |
| Prop Enh vs Prop Ther | −0.150  (0.052) | −2.87 | **.004** | **.006** | [−0.252, −0.047] |
| *Breadth* | 0.121  (0.065) | 1.87 | .061 |  | *[−0.006, 0.248]* |
| *Age* | −0.002  (0.001) | −2.42 | **.015** |  | *[−0.004, 0.000]* |
| *Female* | 0.027  (0.017) | 1.64 | .101 |  | *[−0.005, 0.060]* |
| *Experience* | 0.005  (0.004) | 1.31 | .190 |  | *[−0.002, 0.012]* |
| *Stigma* | 0.027  (0.008) | 3.20 | **.001** |  | *[0.011, 0.044]* |

**Note.** HC3 heteroskedasticity-consistent standard errors. Continuous predictors mean-centered on the analytic subsamples;. All VIFs ≤ 1.59. Significant predictors (p < .05) in bold.
